# Simultaneous PET/MR Imaging of the Locus Coeruleus-Norepinephrine System Reveals Race- and Sex-Specific Aging Trajectories Supporting the Weathering Hypothesis in Alzheimer’s Disease Disparities

**DOI:** 10.64898/2026.12.29.26371554

**Authors:** Yu-Shin Ding, Elizabeth Pirraglia, Anmol Bhatia, Andrew Kelleher, Tivan George, Saniya Jasani, Aleesha Choudry, Jingyun Chen, Ricardo S Osorio, Henry Rusinek

## Abstract

**Background:** This study introduces the “Locus Coeruleus-Norepinephrine (LC-NE) Weathering Hypothesis” to examine the role of the LC-NE system as a potential neurobiological mediator relevant to Alzheimer’s Disease health disparity, focusing on age-related differences in norepinephrine transporter (NET) availability across racial and sex cohorts.

**Methods:** Cognitively unimpaired subjects (N = 120, age range: 55-75 years) underwent 90-minute dynamic simultaneous PET/MRI scans using [^11^C]MRB, a selective NET ligand. Anatomical delineation of the LC was guided by a turbo-spin-echo (TSE) neuromelanin MRI sequence and co-registration with standard atlases (FreeSurfer/MNI). Regional binding potential (*BP_ND_*) was evaluated using principal component analysis (PCA) with Varimax rotation. Multivariable regressions (with age, sex, and race as covariates) and cohort-stratified analyses (African American [AA] vs. White [W]; male vs. female) were performed across PCA components and individual regions of interest (ROIs).

**Results:** PCA yielded a four-component solution (PC1–PC4). Across the full cohort, global *BP_ND_* showed significant age-related decline, with sex emerging as a significant predictor for PC1 and PC4. For PC3 (thalamic subregions), a nominal age × race interaction emerged (*p* = 0.042); stratified analyses revealed significant age-related *BP_ND_* decline in White participants (*β* = −0.088, 95% CI [−0.143, −0.033], *t* = −3.226, *p* = 0.003, *q* = 0.018), whereas levels remained stable in AA participants. Individual ROI analyses revealed distinct racial and sex-specific patterns. AA participants exhibited significant age-related declines in the hypothalamus (expressed as **regression slope with age** (**RSA**, %/yr), along with bootstrap 95% confidence intervals info), i.e., (HTH: −1.5%/yr, 95% CI [−2.4%, −0.5%]), left olfactory cortex (LOfac: −0.6%/yr, [−1.2%, 0.0%]), and right olfactory cortex (ROfac: −0.6%/yr, [−1.1%, −0.1%]), driven largely by AA females. Conversely, White participants showed age-related declines primarily in the red nucleus (RN: −0.6%/yr, [−1.2%, −0.03%]), left thalamus (−0.5%/yr, [−1.0%, −0.1%]), pulvinar (−1.0%/yr, [−1.7%, −0.4%]), and mediodorsal thalamus (−1.0%/yr, [−1.8%, −0.2%]), most prominently in White females. The brainstem showed a strong main effect of sex (with male > female *BP_ND_*) independent of age. Notably, the LC exhibited a significant age-related decline exclusively in the AA cohort (−1.6%/yr, [−2.7%, −0.1%]).

**Conclusions:** These findings reveal distinct racial and sex-specific trajectories in regional NET availability during aging. In particular, the selective vulnerability of the HTH and Olfactory—primary nodes in the LC-regulated stress circuit—alongside LC decline in AA participants provides preliminary neurobiological support for the LC-NE weathering hypothesis, warranting future longitudinal investigation.

## 1. Introduction

Older Black individuals have been under-represented in many prominent Alzheimer’s disease (AD) biomarker studies [1, 2]. This underrepresentation may explain why the current biomarker classification system for AD (i.e., the ATN model [3]) cannot fully account for health disparities in AD risk and may lead to underdiagnosis among Black populations.

Our decades-long research examining norepinephrine (NE) transporter (NET) abnormalities in various human disorders using a NET-selective radiotracer ([^11^C]MRB) has demonstrated a special vulnerability of the locus coeruleus (LC)-NE system to aging and stress (see review [4, 5] and references cited within). Specifically, LC neurons are strategically positioned to exert a broad influence over central nervous system (CNS) function, particularly in the integration and orchestration of the adaptive CNS response to various stressors or challenges. Furthermore, the LC is the earliest site for tauopathy. Recent studies suggest that LC decline is a stronger predictor of the clinical severity of AD symptoms than amyloid-beta (Aβ) or neurofibrillary pathology in cortical or subcortical regions [6–12].

Our preliminary studies in a cohort of aged 25-55 demonstrated that African American (AA) individuals had greater NET availability but experienced a faster decline rate compared to White (W) individuals, suggesting chronic lifetime stress may contribute to health disparities [13]. The objective of this study is to use simultaneous PET/MR Imaging in a larger sample size and an older cohort (ages 55-75) to further investigate the role of the LC-NE system as a critical biomarker and neurobiological mediator of health disparities. Specifically, this project will focus on age-related decline in the LC and LC-projection targets across racial and sex cohorts.

## 2. Materials and Methods

### 2.0. Scope of the Study

To test whether decreased NET availability is associated with stress levels and impaired cognition, NET availability (via simultaneous PET/MR Imaging), stress levels (via *Perceived Stress* and *Discrimination Scales*), blood samples and biomarkers, APOE genotype, vascular risk markers (white matter hyperintensities) were determined, and cognition tests were administered (Time 1 baseline study). Further, to test the predictive value of baseline NET availability for the longitudinal change in cognition, all subjects will return for a two-year follow-up (Time 2 study); repeating the biomarkers measurement and cognition assessments.

This manuscript described one of the findings of these series of data analyses of Time 1 study, focused on specifically the results and the proposed mechanistic hypothesis derived from our dynamic 90-minute simultaneous PET/MRI scans using [^11^C]MRB on the age-related decline in LC and LC-projection targets across racial and sex cohorts. More explicitly between observed neuroimaging associations with stress levels, impaired cognition, and proposed mechanistic explanations will be discussed in future manuscripts.

### 2.1. Participants

Cognitively unimpaired (CDR = 0 and absence of clinical cognitive complaints) eligible Black/African American (AA) and non-Hispanic White (nhW, abbreviated as White) participants without current medical conditions and no psychiatric histories were recruited and participant characteristics (age, gender, sex, education, socioeconomic characteristics, medication exposure, and other health-related variables) were determioned (n = 120, 79 Blacks and 41 Whites participants, age range: 55-75). For this report, each participant underwent a dynamic 90-min simultaneous positron emission tomography and magnetic resonance imaging (PET/MRI) scan on a Siemens Biography mMR system. All scans employed the same NET ligand ([^11^C]MRB), utilizing consistent production and imaging protocols. Each study was approved by the U.S. Food and Drug Administration (FDA) under IND 159596 (original IND 071928), sponsored by Dr. Ding, and our Institutional Review Board (IRB) at New York University School of Medicine (NYU Grossman School of Medicine Federal wide Assurance (FWA00004952)). Informed consent was obtained from all participants following a comprehensive explanation of the study. Race and ethnicity classifications were determined via participant self-identification. Detailed subject characteristics are presented in **Table 1**.

**Table 1.** Subject characteristics.

|  | AA individuals | White individuals | *p* value<sup>a</sup> |
|---|---|---|---|
| Number of subjects | 79 | 41 |  |
| Sex (male/female) | 34/45 | 21/20 | 0.244<sup>b</sup> |
| Age (55-75 years) | 63.81 ± 5.44 | 65.31 ± 5.72 | 0.158 |
| Education (>12 years) | 16.2 ± 2.5 | 17.2 ± 2.0 | **0.026** |
| Activity applied (MBq) | 15.00 ± 1.82 | 15.29 ± 1.34. | 0.115 |
| Injected mass (µg/kg) | 3.22 ± 1.75 | 2.86 ± 1.52 | 0.250 |

<sup>a</sup>*t* test except <sup>b</sup>Chi-square test. Values denote numbers or means (standard deviation; range).
*Bold* values indicate statistical significance (*p*<0.05)

### 2.2. Simultaneous PET/MR Imaging

Imaging was performed using the Siemens Biograph mMR (Siemens Healthineers, Erlangen, Germany), a hybrid system that integrates a 3-Tesla MRI scanner and a PET detector ring (4 × 4 × 20 mm lutetium oxyorthosilicate crystals; intrinsic PET spatial resolution of 4.3 mm full width at half maximum [FWHM] transaxially and axially at 1 cm from the center of the field of view) into a single device. This design enables the simultaneous acquisition of high-resolution anatomical and functional molecular data within a single coordinate space, ensuring precise temporal and spatial alignment without inter-scan patient repositioning and minimizing cross-modality registration error, which is critical for accurate localization of small brainstem nuclei such as the locus coeruleus (LC).

### 2.3. PET Imaging and Data Analysis for the LC-NE System

[^11^C]MRB (a carbon-11 radiolabeled methyl reboxetine) was synthesized at NYU Radiochemistry Lab using a precursor ((*S,S*)-desethyl reboxetine) with high enantiomeric purity (>99.5%), as previously described [14]. Dynamic PET images were acquired immediately following [^11^C]MRB injection over a 90-minutes duration [15–17]. Dynamic [^11^C]MRB PET data were reconstructed using 3D ordered-subset expectation maximization (OSEM) with MR-based attenuation correction. Frame-by-frame motion correction was performed prior to rigid-body alignment with each participant’s native-space structural T1-weighted and neuromelanin-sensitive turbo spin-echo (MR-TSE) images, and registration accuracy within the dorsal pons was visually verified for every scan. Thus, simultaneous PET/MR imaging facilitated intra-subject co-registration, post-processing and data analysis.

To account for inter-individual variability in brainstem anatomy, the LC was manually delineated on individual native-space MR-TSE images by [a trained rater / two independent raters] blinded to demographic variables, following established anatomical landmarks along the lateral floor of the fourth ventricle. Manual LC segmentation demonstrated high reproducibility intra-rater ICC > 0.85). Partial-volume correction was not applied to avoid noise amplification in small brainstem volumes of interest; accordingly, potential partial-volume attenuation in the LC (∼2.5 mm cross-sectional diameter relative to the 4.3 mm intrinsic PET FWHM) is explicitly considered in the Discussion.

The resulting imaging data from cognitive unimpaired controls (AA and nhW) were analyzed to investigate the potential effects of age, biological sex, and race/ethnicity on NET availability. To protect participant privacy, all personally identifiable information was removed; only age, sex, race, and an anonymous participant code were retained for post-processing and data analysis.

#### Regions of Interests (ROIs) for the LC-NE System

Because the LC-NE system exerts widespread influence on arousal, attention, learning, memory, stress, and motor control, multiple ROIs within this LC-NE system were investigated (see Abbreviation list for full ROI nomenclature):

i. . Standard Anatomical ROIs: Cortical and subcortical regions were automatically segmented using FreeSurfer (FS2005) based on MRI atlas templates. These included the left and right amygdala (LAmy, RAmy), nucleus accumbens (LAcc, RAcc), hippocampus (LHip, RHip), olfactory regions (LOfac, ROfac; generated via the Destrieux Atlas [15]), pallidum (LPal, RPal), posterior thalamus (LThlP, RThlP), and insula (Lins, RIns), alongside the brainstem (BS). The occipital cortex was segmented to serve as the reference region.
ii. . MNI Atlas-Derived ROIs: Nine additional ROI masks were developed and validated via the MNI atlas. These regions possess high NET density and exhibit distinct yet interconnected roles in brain function, including the subnuclei of the thalamus (VlP, VPl, Pul, MD), the hypothalamus (HTH), the red nucleus (RN), the dorsal raphe nucleus (DRN), and the bilateral locus coeruleus (L_LC, R_LC).
iii. . Neuromelanin-Guided Manual and Automated LC ROIs: Manually drawn LC ROIs were delineated on individual native-space neuromelanin-sensitive MRI sequences (T1-weighted Turbo Spin Echo, TSE) by [a trained rater / two independent raters] blinded to participant demographics following standardized anatomical landmarks along the lateral floor of the fourth ventricle, yielding X-L-LC, X-R-LC, and X-RL-LC masks. Manual LC delineation demonstrated high intra-rater reproducibility (ICC > 0.85, or consistent anatomical localization across repeated tracings). Additionally, automated masks (LC_auto and pons_auto) were applied using a 7T brain atlas template to provide an objective, observer-independent reference alongside native-space manual tracing.

Subsequent frame-by-frame motion correction and co-registration of dynamic PET, structural MRI, FreeSurfer, and MNI-derived ROI masks for each participant were performed using Firevoxel software (developed at NYU, https://wp.nyu.edu/Firevoxel) via mutual information algorithms, with registration accuracy within the dorsal pons visually verified for every scan. Because the human LC has a small cross-sectional diameter (∼2.5 mm) relative to the 4.3 mm intrinsic PET spatial resolution, partial-volume correction was not applied to avoid noise amplification in small brainstem volumes; accordingly, potential partial-volume attenuation in the LC is explicitly accounted for in the Discussion.

Time-activity curves (TACs) were generated for each region and regional NET uptake of [^11^C]MRB was quantified as binding potential (*BP_ND_*), which reflects the density of available transporters [4, 5]. *BP_ND_* was calculated automatically using the multilinear reference tissue model 2 (MRTM2) [15], with the occipital cortex serving as the reference region (a region with negligible density of NET and absence of specific binding, based on prior validation [16–17]. Furthermore, it has been previously demonstrated that MRTM2-derived *BP_ND_* estimates correlate highly with values derived from invasive arterial blood sampling, justifying the omission of blood sampling in this protocol [17].

### 2.4. Comparison of Two LC Biomarkers for PET and MR via Simultaneous PET/MR Imaging

In vivo visualization of the LC has historically been challenging due to its small volume and lack of distinct macro-anatomical landmarks. To address this, high-resolution T1-weighted Turbo Spin Echo (T1-TSE) MRI sequences were utilized to target neuromelanin (NM), which accumulates in the LC via the oxidation of norepinephrine. Simultaneous PET/MR imaging provided a unique framework to directly compare two distinct LC biomarkers within identical, manually drawn LC-ROIs: NET density (quantified as *BP_ND_* via PET) and NM accumulation (quantified as the contrast-to-noise ratio [CNR] via MRI). Manual LC segmentation and NM signal quantification followed the validated protocol described in the reference [18].

### 2.5. Statistical Analysis

Preliminary linear regression diagnostics, including histograms and normal probability–probability (P–P) plots of residuals, indicated departures from normality in models using untransformed binding potential (*BP_ND_*) values. *BP_ND_* values were therefore transformed as ln(*BP_ND_* + 1) for subsequent analyses. Adding a constant of 1 accommodated zero and negative estimates attributable to low specific binding and measurement noise. Multiple linear regression analyses were performed to examine the associations of the two locus coeruleus (LC) biomarkers, NET and NM, with age, sex, and race.

To reduce dimensionality and redundancy, left and right hemispheric values for bilateral structures were averaged, yielding 19 regions of interest (ROIs). Principal component analysis (PCA) with varimax rotation was then applied to summarize the 19 ROIs as a smaller set of components. Prior to extraction, data suitability for factorization was confirmed using the Kaiser-Meyer-Olkin (KMO) [19] measure of sampling adequacy and Bartlett’s test of sphericity [20]. The optimal number of PCs to retain was determined by balancing three criteria:

1. Visual inspection of the scree plot to locate the inflection point where subsequent components yielded diminishing returns in explained variance.
2. The biological and structural interpretation of the components based on factor loadings.
3. The cumulative percentage of total variance explained to ensure adequate preservation of original dataset’s information.

Individual PC scores were derived using the regression method and reported in tabular format. For the primary analyses, linear regression models were used to test each component score (PC) as a function of age, sex, and race. Secondary analyses were performed to evaluate two-way interactions among these demographic variables (age × sex, age × race, sex × race). A sensitivity power analysis was conducted using G*Power (version 3.1.9.7) for a fixed-effects linear regression model to estimate the detectable effect size for an interaction term in the sample. Lower-order main effects were strictly retained whenever their corresponding two-way interaction was evaluated. Significant interactions were followed by stratified, post-hoc subgroup analyses. Finally, exploratory linear regressions were performed on selected individual ROIs across the entire sample and in subgroups stratified by sex and race (with outliers exceeding 3 standard deviations (SD) excluded).

In the stratified analyses, sex effects are reported as unstandardized regression coefficients (*β*) with 95% BCa confidence intervals. For age associations, unstandardized age-related regression slopes from linear models predicting ln(*BP_ND_*+1) were converted to estimated regression slopes for age in percent per year (RSA, %/yr) using RSA = 100 × [exp(m) − 1], where *m* is the unstandardized slope of age predicting ln(*BP_ND_*+1 [13]. This transformation expresses the modeled percentage change in (*BP_ND_*+1) associated with each additional year of age.

For the primary analyses, *p*-values were adjusted across PCA models using the Benjamini-Hochberg false discovery rate (FDR) procedure, and the corresponding *q*-values are reported. Secondary analyses of individual ROI outcomes were exploratory; only regression coefficients (β, or RSA) and bootstrap 95% confidence intervals are reported, without adjustment for multiple comparisons. These findings are interpreted as descriptive and hypothesis-generating. As a sensitivity analysis for all models, bias-corrected and accelerated (BCa) 95% confidence intervals were estimated using 1,000 bootstrap resamples. These intervals quantify uncertainty but do not account for multiple testing. The principal component analysis and all linear regression modelling were performed using IBM SPSS Statistics (version 28.0.1.1).

### 2.6. PCA Morphometry Mapping

The PCA-based morphometric mapping was visualized in the standard 1mm MNI152 reference space, with distinct colors assigned to the four principal components (PC1: pink; PC2: red; PC3: green; PC4: blue). Anatomical ROIs from multiple atlases were integrated into a unified label volume using nearest-neighbor resampling. Any probabilistic maps were converted into discrete segmentations using voxel-wise maximum-probability assignment (argmax) before resampling. To resolve overlapping anatomical labels, smaller ROIs nested within larger structures (e.g., the locus coeruleus within the brainstem, and thalamic subnuclei within the whole thalamus) were assigned priority over their encompassing regions. The resulting unified atlas enabled consistent anatomical localization and color-coded visualization of the four PCs in MNI152 space.

## 3. Results

### 3.1. Study Subject Characteristics

Detailed study subject characteristics are described in **Table 1**.

### 3.2. Comparison of Two LC Biomarkers for PET and MR via Simultaneous PET/MR Imaging

The locus coeruleus (**LC**) norepinephrine transporter (**NET)** signals, quantified as *BP_ND_*, were derived from [^11^C]MRB-PET using the MRTM2 method as *ln(BP_ND_+1)* value. Across all participants, a significant linear relationship demonstrated that LC *BP_ND_* declines with age (*β* = −0.10, SE = 0.004, t = −2.286, *p* = 0.024, 95% CI [−0.18, −0.001]) (**Figure 1**). This age-related decline in RL-LC *BP_ND_* was more pronounced in African American (AA) subjects than in White subjects, exhibits slope of −0.017 and −0.0081, respectively. Multiple regression analysis revealed that NET *BP_ND_* is significantly associated with sex (*p* = 0.035), age (*p* = 0.031), and CNR (*p* = 0.026). The regression coefficient of 1.835 for ln(*BP_ND_+1)* on CNR indicates that a 1-unit increase in CNR is associated with a greater than 5.3-fold increase (or over 500% increase) in the transformed binding potential value, defined by 100 x (exp(*β*)-1)%.

**Figure 1.**
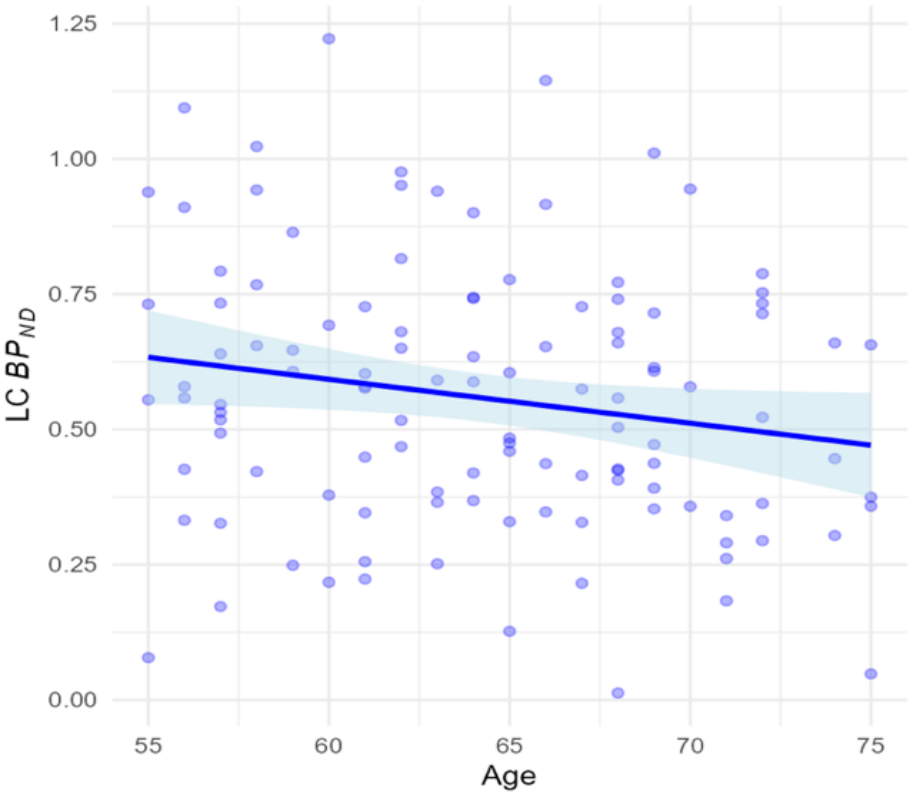
[^11^C]MRB-PET illustrates that age was significantly associated with the *BP_ND_* of LC for all participants; a linear relationship demonstrates that the *BP_ND_* of LC declines with age.

Neuromelanin-sensitive MRI signal in the locus coeruleus, quantified as the contrast-to-noise ratio (*CNR*), demonstrated age-related associations that varied when stratified by race. Across all participants (**Figure 2A**), *CNR* showed a modest, non-significant nonlinear association with age (*β* = −0.0001, 95% CI [−0.0003, 0.0001], *t* = −1.31, *p* = .193), approximated by an inverted U-shaped quadratic function (*y* = −0.0001*x*² + 0.0151*x* −0.3058). This overall pattern appears to be driven primarily by the age-related trajectory among White participants. Among African American (AA) participants (**Figure 2B**), *CNR* showed little evidence of age-related change, with an essentially flat linear relationship (*y* = 0.0005*x* + 0.1577). In contrast, White participants (**Figure 2C**) demonstrated a significant quadratic association with age (*β* = −0.00039, 95% CI [−0.00076, −0.00001], *t* = −2.09, *p* = .044). Specifically, among White participants, *CNR* increased from approximately ages 55 to 60, showed a positive association between ages 55 and 65 (*β* = 0.206, 95% CI [0.027, 0.385], *p* = .028), and declined more steeply between ages 66 and 75 (slope = −0.0078).

**Figure 2.**
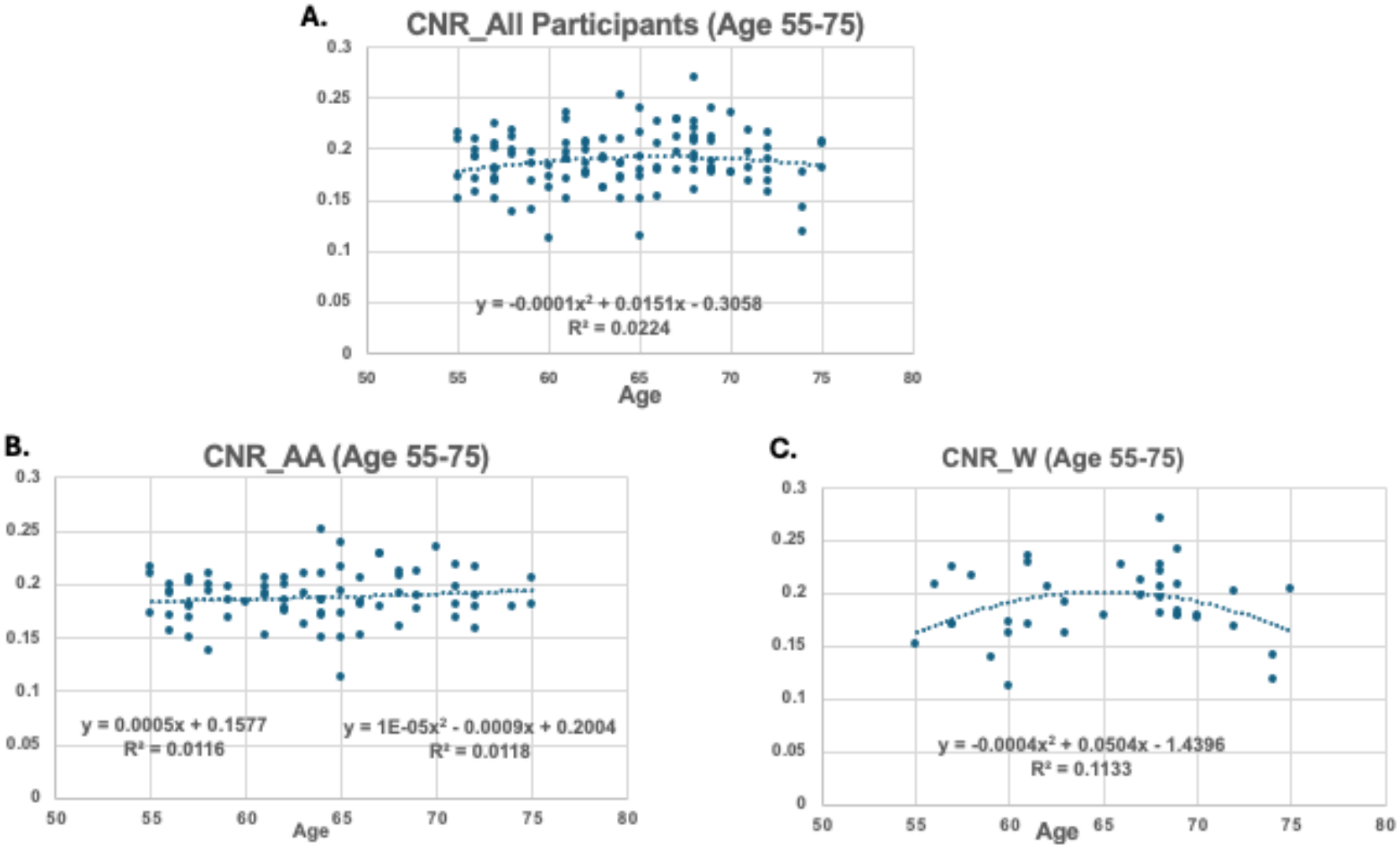
Non-linear relationship between CNR and age across racial subgroups. (**A**) Modest, non-significant quadratic trend across all participants. (**B**) Flat linear trajectory in AA participants, with a slope not significantly different from zero. (**C**) Distinct inverted U-shaped quadratic relationship between CNR and age in White participants.

### 3.3. Principal Component Analysis

Prior to component extraction, data suitability for factorization was evaluated. The Kaiser-Meyer-Olkin [19] measure of sampling adequacy indicated a high proportion of common variance among the target variables (KMO = 0.86). Additionally, Bartlett’s test of sphericity [20] was significant (χ²= 2047.12, *p* < 0.001) confirming that the correlation matrix possessed sufficient structured relationships for component extraction.

Principal Component Analysis with Varimax rotation yielded a four principal component (PC) solution based on the structural interpretation of the factor loadings (**Table 2**) and the inflection point of the Scree plot. Combined, these four principal components accounted for 77% of the total variance. PC1 (Eigenvalue = 5.84, 31% variance explained) was heavily characterized by subcortical and limbic regions. PC2 (Eigenvalue = 3.63, 19% variance explained) clustered midline and brainstem nuclei. PC3 (Eigenvalue = 3.40, 18% variance explained) was exclusively defined by thalamic subregions. PC4 (Eigenvalue = 1.79, 9% variance explained) isolated monoaminergic brainstem nuclei. The itemized factor structure, including all individual ROI loadings meeting the primary retention threshold of >0.60, is detailed in **Table 2**.

**Table 2.** Rotated Component Matrix – Factor Loadings.

| ROI | PC1 | PC2 | PC3 | PC4 |
|---|---|---|---|---|
| Putamen | .876 |  |  |  |
| Hippocampus | .807 |  |  |  |
| Amygdala | .789 |  |  |  |
| Pons | .757 |  |  |  |
| Pallidum | .753 |  |  |  |
| Brain stem | .739 |  |  |  |
| Caudate | .733 |  |  |  |
| Insula | .683 |  |  |  |
| Hypothalamus |  | .890 |  |  |
| Olfactory |  | .781 |  |  |
| Accumbens (Acc) |  | .761 |  |  |
| Red Nucleus (RN) |  | .731 |  |  |
| Medial dorsal nucleus (MD) |  |  | .768 |  |
| Ventrolateral posterior nucleus |  |  | .751 |  |
| Thalamus |  |  | .738 |  |
| Ventral posterolateral nucleus |  |  | .729 |  |
| Pulvinar nucleus |  |  | .635 |  |
| Locus Coeruleus (LC) |  |  |  | .857 |
| Dorsal Raphe Nucleus (DRN) |  |  |  | .690 |

Extraction Method: Principal Component Analysis.
Rotation Method: Varimax with Kaiser Normalization.
i. Factor loadings <0.66 are suppressed for clarity.
ii. Rotation converged in 8 iterations.
iii. All *BP<sub>ND</sub>* values were log-transformed as ln (*BP<sub>ND</sub>*+1).

Neuroimaging profiles of the LC-NE system, encompassing the LC cell body and its projection pathways, are illustrated in **Figure 3**. PCA morphometry mapping visually highlights the anatomical distributions of the four components across their distinct ROI groupings is shown in **Figure 4**.

**Figure 3.**
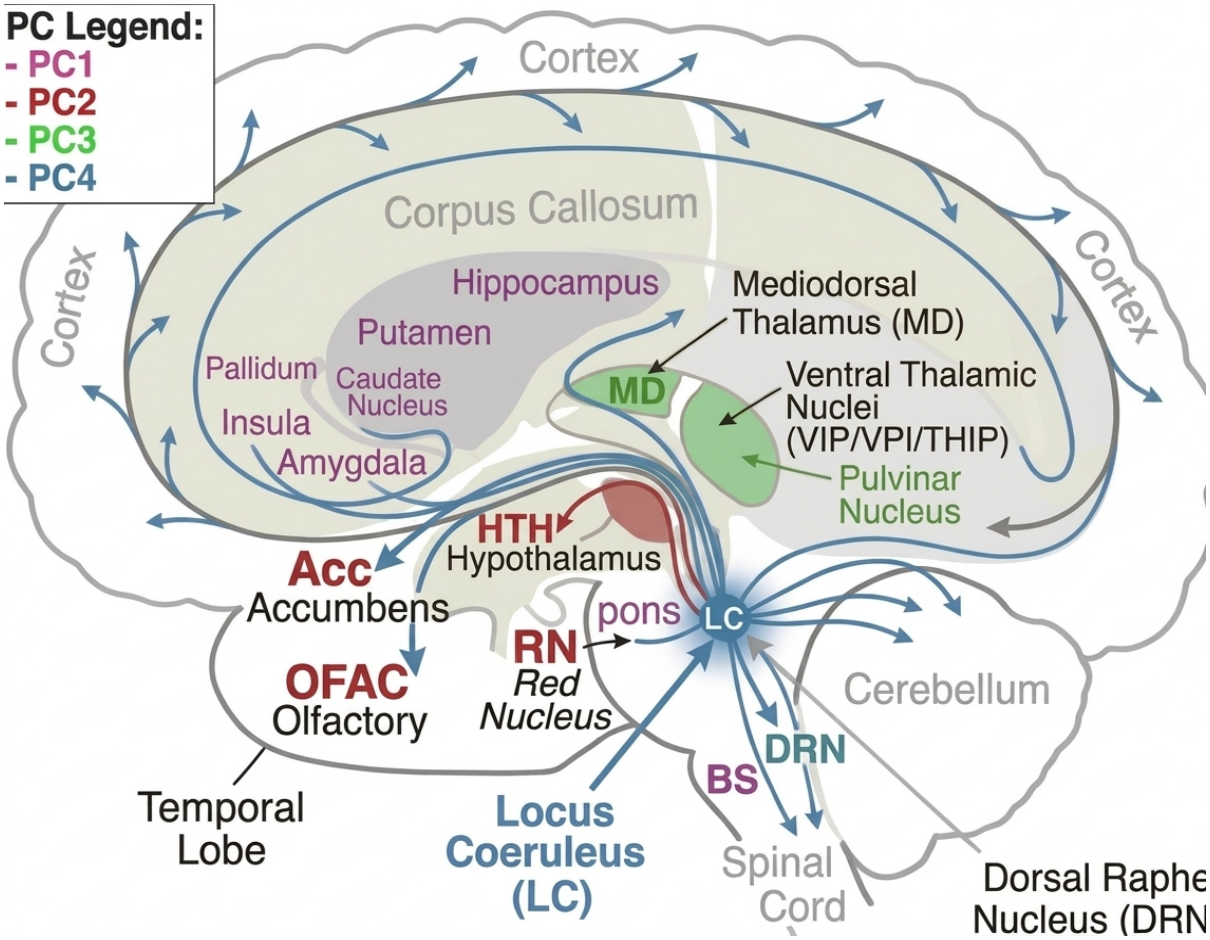
Brain Image of the LC-NE system: LC cell body and its projections.

**Figure 4.**
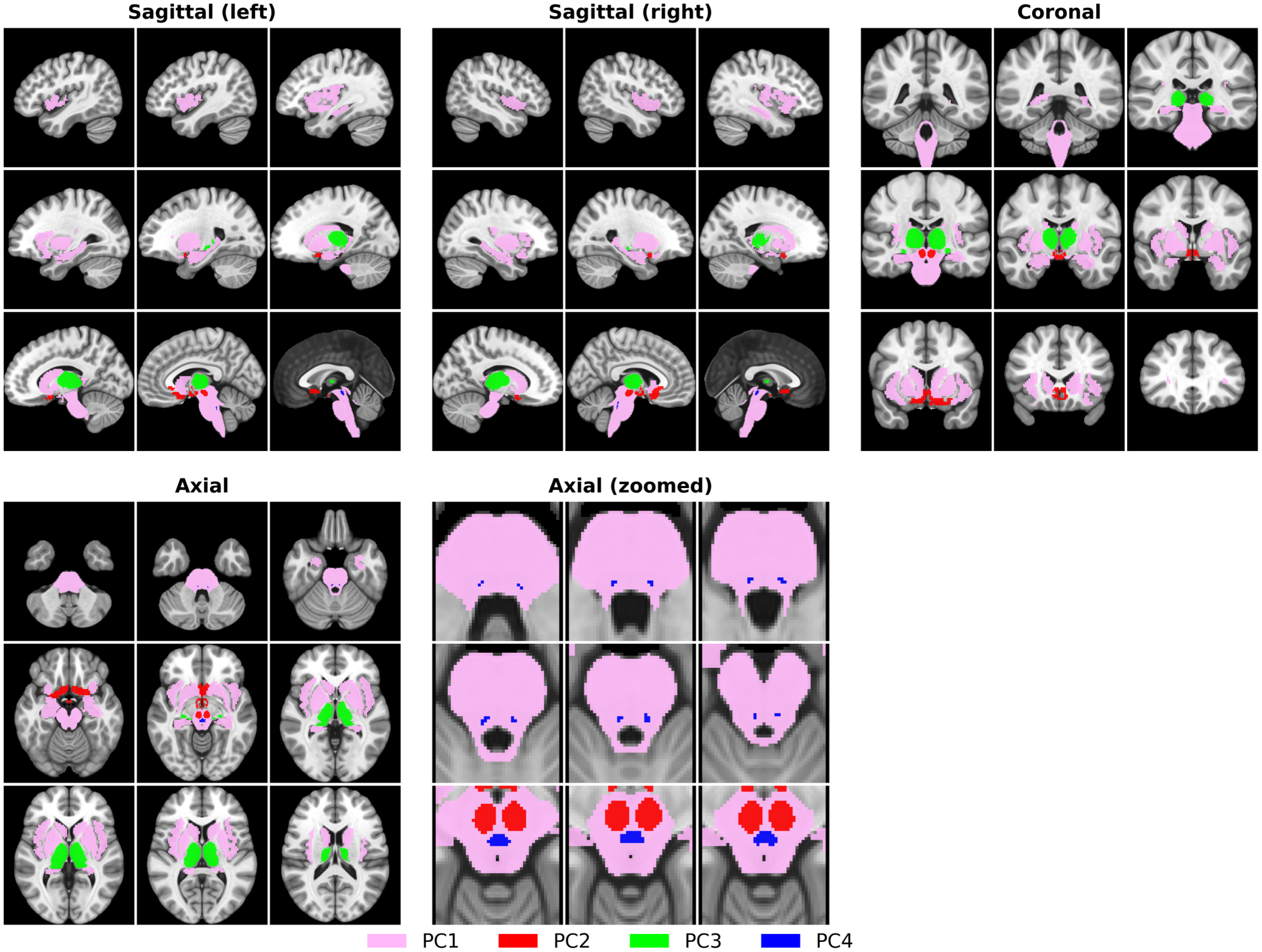
PCA Morphometry Mapping: PC1-4

#### 3.3.1. Primary Multivariable Regression Analyses of PC1-PC4

Separate multivariable linear regression models were constructed **f**or each principal component. For the model representing subcortical and limbic regions (PC1), *BP_ND_* did show a *nominally* significant age-related decline (*p* = 0.048, *q* = 0.086) (**Table 3**). However, sex was a significant predictor of PC1 loadings, with men exhibiting higher values than women (*β* = 0.515, 95% CI [0.148, 0.883], *t* = 2.78, *p* = 0.006, *q* = 0.024).

**Table 3.** Outcomes of Primary Multivariable Regression Analyses of PC1-PC4.

| **PC outcome** | **Model predictor** | **Nominal *p*-value** | **FDR *q*-value** | **significance** |
|---|---|---|---|---|
| PC1 | age | 0.048 | 0.086 | ~~Trend~~ **significant** |
|  | race | 0.336 | 0.367 | ns |
|  | sex | 0.006 | 0.024 | **FDR-significant** |
| PC2 | age | 0.003 | 0.024 | **FDR-significant** |
|  | race | 0.216 | 0.259 | ns |
|  | sex | 0.039 | 0.086 | **significant** |
| PC3 | age | 0.009 | 0.027 | **FDR-significant** |
|  | race | 0.077 | 0.116 | ns |
|  | sex | 0.107 | 0.143 | ns |
| PC4 | age | 0.05 | 0.086 | **significant** |
|  | race | 0.391 | 0.391 | ns |
|  | sex | 0.005 | 0.024 | **FDR-significant** |

For the model encompassing midline and brainstem nuclei (PC2: HTH, Acc, Ofac, RN), *BP_ND_* showed a significant age-related decline (*β* = −0.051, 95% CI [−0.084, −0.018], *t* = −3.03, *p* = 0.003, *q* = 0.024). Sex was a nominally significant predictor, with men exhibiting higher PC2 loadings than women (*β* = 0.386, 95% CI [0.019, 0.753], *t* = 2.087, *p* = 0.039, *q* = 0.086).

For the model defined by thalamic subregions (PC3: VPI, VIP, Pul, THIP), *BP_ND_* decreased significantly with age (*β* = −0.045, 95% CI [−0.078, −0.012], *t* = −2.68, *p* = 0.009, *q* = 0.027).

Finally, the model representing monoaminergic brainstem nuclei (PC4: LC, DRN) older age was associated with lower *BP_ND_*, though this association was only a trend after FDR correction (*β* = −0.033, 95% CI [−0.067, 0.000], *t* = −1.98, *p* = 0.050, *q* = 0.086). Sex was a significant predictor in this model, though in this case, with men exhibiting lower PC4 loadings than women (*β* = −0.528, 95% CI [−0.895, −0.160], *t* = 2.849, *p* = 0.005, *q* = 0.024).

Not all associations remained statistically significant after false discovery rate (FDR) correction. The corresponding *p*- and *q*-values are reported in **Table 3**.

#### 3.3.2. Interaction Analyses of PC1-PC4 by Age, Race and Sex

Using individual principal components (PCs) as outcomes, a secondary analysis was conducted to examine the interactive effects of age, sex, and race, including age × sex, age × race, and sex × race interactions. Sensitivity power analysis indicated that with N = 120, the interaction models had 80% power (α = 0.05) to detect effects of f² ≥ 0.066 (small-to-medium). Power was further limited by unequal subgroup sizes (79 AA vs. 41 NHW; 55 men vs. 65 women). Interaction tests therefore may have been underpowered to detect smaller effects. The nominal interactions should be interpreted as exploratory and need replication in larger, more balanced samples.

There were no significant interaction effects for PC1, PC2, or PC4. For PC3, there was a nominal age × race interaction (*β* = −0.070, 95% CI [−0.138, −0.002], *t* = −2.056, *p* = 0.042, *q* = 0.126) which did not survive FDR correction, and the bootstrap 95% BCa CI also included zero (−0.146 to 0.011). In exploratory race-stratified analyses, age was not significantly associated with *BP_ND_* in PC3 among 79 Black/African American (AA) participants (*β* = −0.018, 95% CI [−0.060, 0.024], t = −0.847, *p* = 0.400, *q* = 0.400). Among 41 White participants, older age was significantly associated with lower *BP_ND_* of thalamus and its sub-regions (PC3) (*β* = −0.088, 95%CI [−0.143, −0.033], *t* = −3.226, *p* = 0.003, *q*= 0.018, bootstrap 95% BCa CI: −0.151 to −0.021) (**Figure 5**).

**Figure 5.**
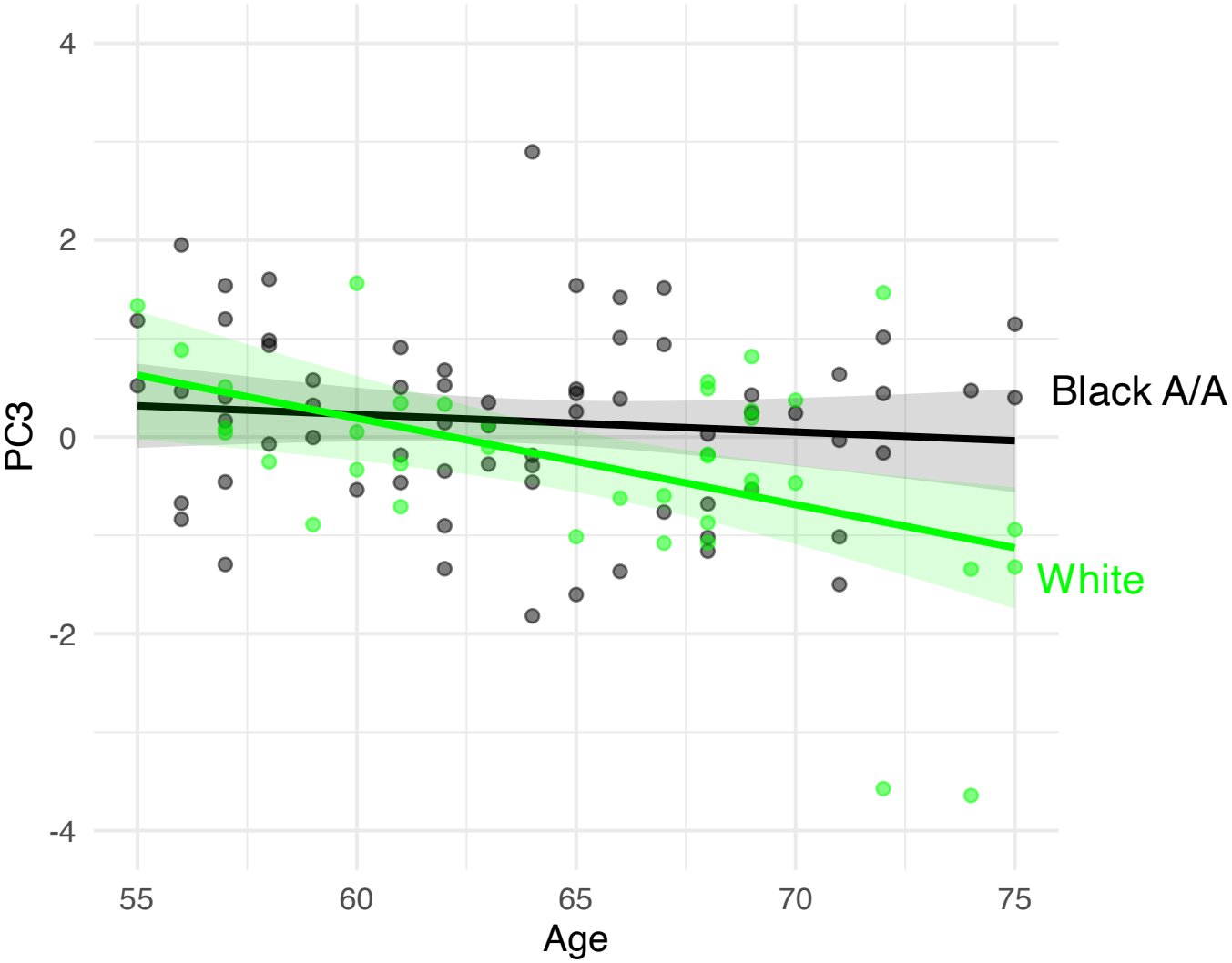
*Interactions Analysis of PC3, after stratification with race over Age* (slope of −0.09 for W, and slope of −0.02 for Black).

### 3.4. Regression Analysis of Individual ROIs

Although region-of-interest principal component analysis (ROI-PCA) reduces the dimensionality of the data by consolidating numerous ROIs into a smaller set of principal components, thereby reducing the multiple-comparison burden and potentially improving the signal-to-noise ratio (SNR) by capturing shared patterns of variance across brain regions, this approach has inherent limitations. Specifically, PCA may obscure the contributions of individual anatomical structures to an observed effect, making it difficult to attribute component-level findings (e.g., PC2) to specific brain regions and limiting their biological interpretability. To address this limitation, exploratory multivariable regression analyses were also conducted on selected individual ROIs to further characterize region-specific associations; regions with low NET density and high non-specific tracer binding, such as caudate, putamen and pallidum, were excluded based on our previous imaging studies [4, 5].

#### 3.4.1. Exploratory Multivariable Regression Analyses of Individual ROIs

*BP_ND_* values from 24 key regions of interest (ROIs), including left (L) and right (R) hemispheric regions, were evaluated using multivariable regression models with age, sex, and race entered simultaneously as covariates. This modeling approach allowed the independent associations of each predictor with *BP_ND_* to be assessed while accounting for potential confounding by the other demographic variables.

The models identified nominal age-related declines in *BP_ND_* across several ROIs. These included the hypothalamus (HTH: RSA = −1.2%/yr, bootstrap 95% BCa CI: −0.019 to −0.004), medial dorsal nucleus of the thalamus (MD: RSA = 0.5%/yr, bootstrap 95% BCa CI: −0.010 to −0.001), red nucleus (RN: RSA = 0.5%/yr, bootstrap 95% BCa CI: −0.008 to 0.000), and right olfactory (ROfac: RSA = −0.3%/yr, bootstrap 95% BCa CI: −0.007 to −0.00001). These findings should be considered exploratory.

#### 3.4.2. Interaction Analysis of Individual ROIs

Interaction analyses were conducted on the individual regions of interest (ROIs) associated with PC2–PC4 to further characterize the demographic factors underlying the component-level findings. As with the analyses of the PCs, interaction tests were underpowered to detect smaller effects. The nominal interactions should be interpreted as exploratory and need replication in larger, more balanced samples.

For the medial dorsal nucleus of the thalamus (MD), the age × race interaction was nominally significant after adjustment for the main effects of age and race (*β* = −0.009, bootstrap 95% BCa CI: −0.018 to 0.001). Subsequent race-stratified analyses demonstrated significant age-related declines in regional *BP_ND_* among White participants (*β* = −0.010, bootstrap 95% BCa CI: −0.018 to −0.002), whereas the association did not reach statistical significance among Black participants (**Figure 6**).

**Figure 6.**
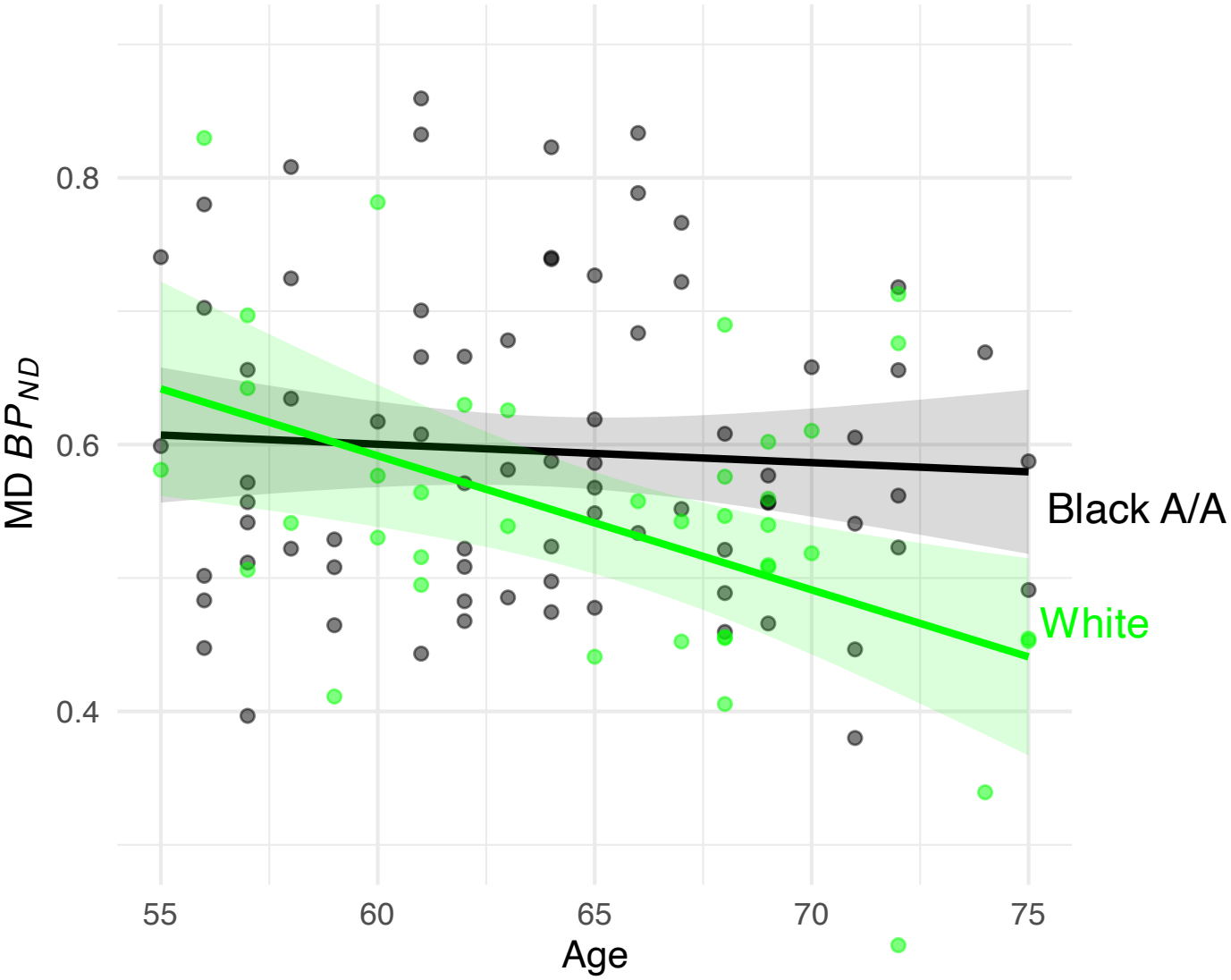
Association between age and *BP_ND_* in the medial dorsal nucleus of the thalamus (MD), stratified by race. An age-related decline in *BP_ND_* was statistically significant among White participants but not among Black participants.

A nominally significant age × sex interaction was identified in the red nucleus (RN; *β* = 0.011, bootstrap 95% BCa CI: 0.004 to 0.018). Although this interaction did not survive FDR correction, the bootstrap 95% BCa CI did not include zero, which suggests the estimate held up under resampling and wasn’t driven by violated distributional assumptions or a few influential observations. However, bootstrapping does not correct for multiple comparisons, so this finding should still be considered as an exploratory finding. Follow-up analyses stratified by sex revealed significant age-related declines in regional *BP_ND_* among female participants (*β* = −0.009, bootstrap 95% BCa CI: −0.014 to −0.004), whereas no statistically significant association between age and *BP_ND_* was observed among male participants (**Figure 7**).

**Figure 7.**
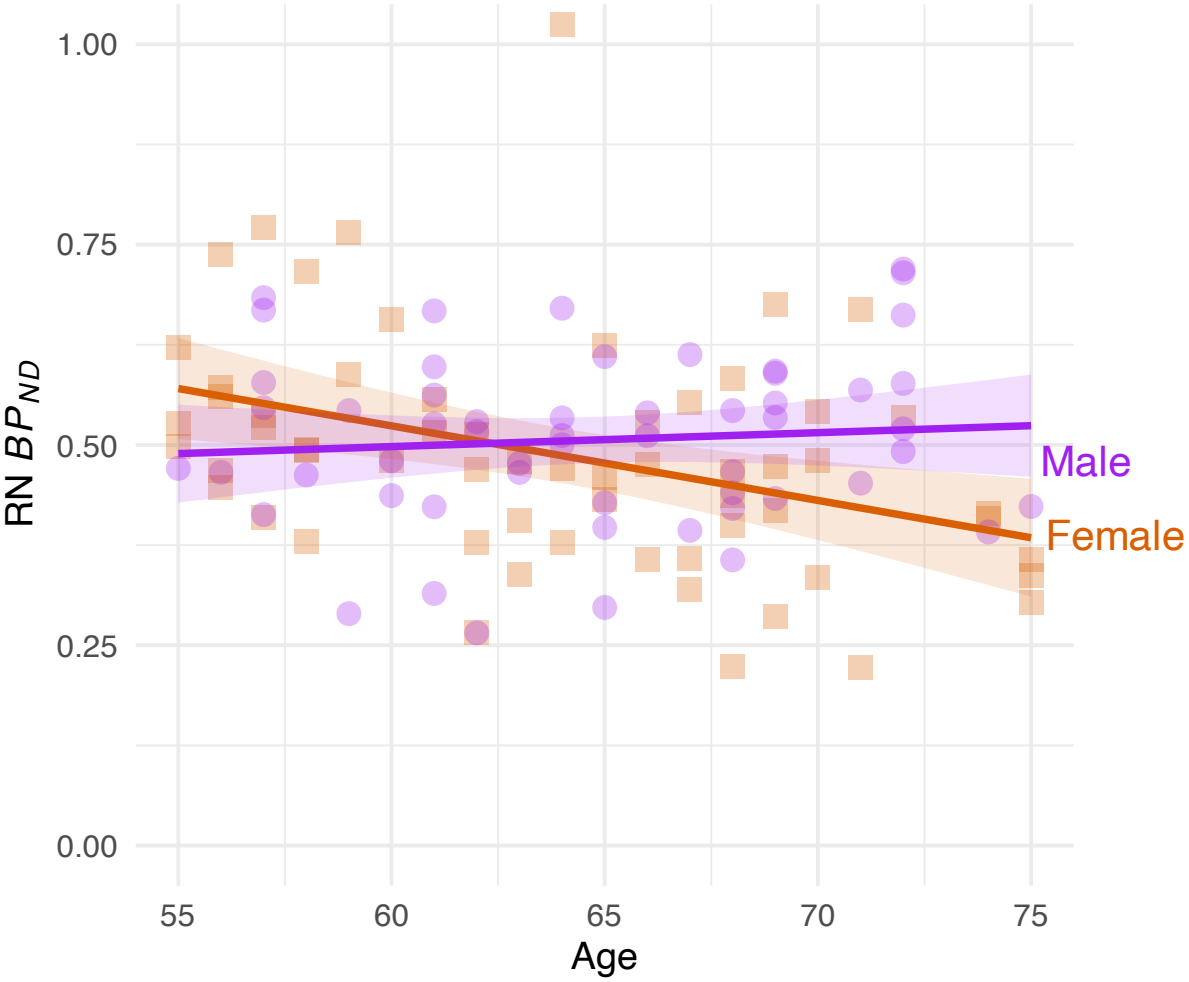
Association between *BP_ND_* and age in the red nucleus (RN), stratified by sex. An age-related decline in *BP_ND_* was statistically significant among female participants but not among male participants.

#### 3.4.3. Stratified Analyses

##### (a). Stratified Analyses by Race

Stratified analyses by race revealed differed patterns for both age-related decline and sex differences in *BP_ND_* between the AA and White cohorts; the data for the differences in age-related decline are presented as (RSA, bootstrap 95%CI), and the data for sex differences are presented as (β, bootstrap 95%CI) (Table 4)

- **AA-Specific Age-related Decline:** Among AA participants, significant age-associated reductions in *BP_ND_* were observed in the hypothalamus (HTH: −1.5%/yr, [−2.4%/yr, −0.5%/yr])) and the left and right olfactory region (LOfac: −0.7%/year, [−1.19%/yr, 0.0%/yr]; ROfac: −0.6%/year, [−1.1%/yr, −0.1%/yr]). Notably, the manually delineated right locus coeruleus (R_LC) also exhibited significant age-related decline in *BP_ND_* among AA participants (−1.6%/year, [−2.7%/yr, −0.1%/yr]), whereas no significant age-related change was observed among White participants.
- **White-Specific Age-related Decline:** In contrast, White participants exhibited significant age-related reductions in *BP_ND_* in the red nucleus (RN; −0.6%/yr, [−1.2%/yr, −0.03%/yr]), left thalamus (LThIP; − 0.5%/yr, [−1.0%/yr, −0.1%/yr]), pulvinar (Pul; −1.0%/yr, [−1.7%/yr, −0.4%/yr]), and mediodorsal nucleus of the thalamus (MD; −1.0%/yr, [−1.8%/yr, −0.2%/yr]). These regional age-related declines did not reach statistical significance among AA participants.

**Table 4.** Stratification by Race.

| **ROI** | **Race Group(s)** | **Significant Factor** | **Direction / Magnitude** |
|---|---|---|---|
| **BS** | AA & W | Sex | M > F (AA: 0.052, [0.001, 0.099]);<br>(W: 0.075, [0.034, 0.119]) |
| **HTH** | AA only | Age | Age decline (-1.5%/yr, 4 |
| **LOfac** | AA only | Sex & Age | M > F (β=0.055, [0.002, 0.114]);<br>Age decline (-0.6%/yr, [-1.19%/yr, 0.0%/yr]) |
| **ROfac** | AA only | Sex & Age | M > F (β=0.051, [0.001, 0.098]);<br>Age decline (-0.6%/yr, [-1.1%/yr, -0.1%/yr]) |
| **X_R_LC** | AA only | Age | Age decline (-1.6%/yr, [-2.7%/yr, -0.1%/yr]) |
| **LIns** | W only | Sex | M > F (0.061, [0.019, 0.102]) |
| **RN** | W only | Sex & Age | M > F (0.074, [0.006, 0.144]);<br>Age decline (-0.6%/yr, [-1.2%/yr, -0.03%/yr]) |
| **LTHIP** | W only | Age | Age decline (-0.5%/yr, [-1.0%/yr, -0.1%/yr]) |
| **Pul** | W only | Age | Age decline (-1.0%/yr, [-1.7%/yr, -0.4%/yr]) |
| **MD** | W only | Age | Age decline (-1.0%/yr, [-1.8%/yr, -0.2%/yr]) |

*\*Only ROIs with significant values are listed here.*
*For sex association, data are presented as (β, bootstrap 95%CI).*
*For age association (negative), data are presented as (RSA, bootstrap 95%CI).*

Furthermore, sex differences in *BP_ND_* were highly region- and cohort-specific, the data for sex differences are presented as (unit, bootstrap 95%CI) (**Table 4**).

- **AA-Specific Sex Effects:** Among AA participants, males exhibited significantly higher *BP_ND_* than females in the left and right olfactory region; LOfac: (0.055, [0.002, 0.114]; ROfac: (0.051, [0.001, 0.098]), respectively.
- **White-Specific Sex Effects:** Among White participants, significant sex differences were observed in the left insula (Lins: (0.061, [0.019, 0.102]) and red nucleus (RN: 0.074, [0.006, 0.144]), with higher *BP_ND_* values in males than in females.
- **Sex effect across racial groups.** In contrast to these regional- and cohort-specific findings, the brainstem (BS) exhibited a consistent robust sex difference across both racial groups, with males demonstrating significantly higher *BP_ND_* values than females, independent of age; (AA: 0.052, [0.001, 0.099]); (W: 0.075, [0.034, 0.119]).

##### (b). Stratified Analyses by Sex

Age-related declines in *BP_ND_* were observed predominantly among female participants, with no statistically significant age associations detected in male participants across the ROIs listed in **Table 5**.

**Table 5.**
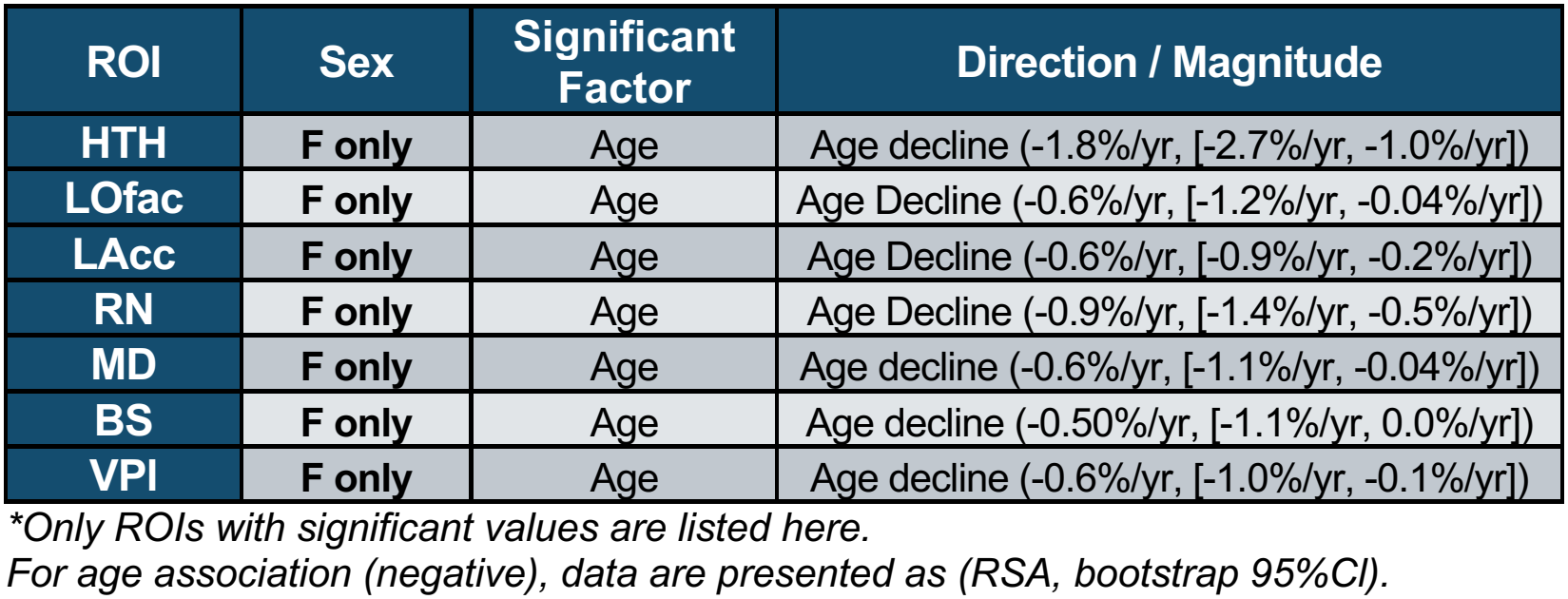
Stratification by Sex.

| **ROI** | **Sex** | **Significant Factor** | **Direction / Magnitude** |
|---|---|---|---|
| **HTH** | **F only** | Age | Age decline (-1.8%/yr, [-2.7%/yr, -1.0%/yr]) |
| **LOfac** | **F only** | Age | Age Decline (-0.6%/yr, [-1.2%/yr, -0.04%/yr]) |
| **LAcc** | **F only** | Age | Age Decline (-0.6%/yr, [-0.9%/yr, -0.2%/yr]) |
| **RN** | **F only** | Age | Age Decline (-0.9%/yr, [-1.4%/yr, -0.5%/yr]) |
| **MD** | **F only** | Age | Age decline (-0.6%/yr, [-1.1%/yr, -0.04%/yr]) |
| **BS** | **F only** | Age | Age decline (-0.50%/yr, [-1.1%/yr, 0.0%/yr]) |
| **VPI** | **F only** | Age | Age decline (-0.6%/yr, [-1.0%/yr, -0.1%/yr]) |

*\*Only ROIs with significant values are listed here.*
*For age association (negative), data are presented as (RSA, bootstrap 95%CI).*

Among females, significant age-related declines were identified in the hypothalamus (HTH), left olfactory region (LOfac), left accumbens (LAcc), red nucleus (RN), medial dorsal nucleus of the thalamus (MD), brainstem (BS), and ventral posterolateral nucleus of the thalamus (VPl). The association for the BS was less robust, as statistical significance was lost after outlier removal.

##### (c). Combined Interpretation (Race(Table4) + Sex(Table 5) Stratifications)

As summarized in Table 6, these data isolate specific ROIs that are vulnerable to compound demographic factors.

**Table 6.** Combined Interpretation.

| **ROI** | **Primary Driver (Race)** | **Primary Driver (Sex)** | **Combined Race + Sex Stratification** |
|---|---|---|---|
| **HTH** | AA only<br>(-1.5%/yr, [-2.4%/yr, -0.5%/yr]) | Female<br>(-1.8%/yr, [[-2.7%/yr, -1.0%/yr])) | High vulnerability in AA Females |
| **LOfac** | AA only<br>(-0.6%/yr, [-1.19%/yr, 0.0%/yr])) | Female<br>(-0.6%/yr, [-1.2%/yr, -0.04%/yr])) | High vulnerability in AA Females |
| **RN** | W only<br>(-0.6%/yr, [-1.2%/yr, -0.03%/yr])) | Female<br>(-0.9%/yr, [-1.4%/yr, -0.5%/yr]) | High vulnerability in White Females |
| **MD** | W only<br>(-1.0%/yr, [-1.8%/yr, -0.2%/yr]) | Female<br>(-0.6%/yr, [-1.1%/yr, -0.04%/yr]) | Sensitivity in White Females |
| **BS** | Both (Male > Female) | Both (Age stable) | Strong Sex effect (M > F) regardless of age |

**\*** *For age association (negative), data are presented as (RSA, bootstrap 95%CI).*

For the HTH and olfactory regions, the age-related decline was driven exclusively by the African American (AA) cohort for race and by female participants for sex, with no statistically significant age associations detected in male participants across the ROIs listed in **Table 5**. Notably, female participants exhibited a particularly pronounced decline of 1.8% per year in the HTH. Taken together, these findings indicate a profile of heightened vulnerability in AA females.

Conversely, for the red nucleus (RN) and thalamic regions (MD/Pul), the age-related decline was driven exclusively by the White cohort for race and remained isolated to female participants for sex. Specifically, within the RN, age-related declines were 0.6% per year among White participants and 0.9% per year among female participants. Together, these findings indicate a profile of heightened vulnerability in White females.

In contrast to these region-specific age associations, the brainstem (BS) demonstrated a significant main effect of sex across the full sample (*p* < 0.001), with males exhibiting higher *BP_ND_* values than females independent of chronological age. Although a nominal age-related association was observed in the BS among female participants (*p* = 0.040), it did not survive outlier removal.

Collectively, the findings suggest potentially distinct demographic patterns of age-related changes in regional *BP_ND_*: declines in the HTH and olfactory regions were more evident among AA participants, whereas declines in the MD, Pul, and RN were more evident among White participants. Furthermore, sex-stratified analyses indicated that several regional age associations were detectable among female but not male participants. These observations highlight the value of examining demographic subgroups in neuroimaging research to characterize heterogeneity in regional brain aging.

## 4. Discussion

Neuroimaging studies using modalities such as functional magnetic resonance imaging (fMRI) and positron emission tomography (PET) face an important analytical choice: whether to examine individual regions of interest (ROIs) independently or apply dimensionality-reduction techniques, such as principal component analysis (PCA), to characterize shared patterns of regional variation. In our initial principal component (PC) analyses, both PC2 (including HTH and Ofac) and PC3 (comprising the thalamus and its subregions) were significantly associated with an age-related decline in NET availability (FDR-corrected). In stratified analyses, while PC3 exhibited a significant association in White participants, PC2 did not reach statistical significance in AA participants. However, exploratory analyses of individual ROIs—after removing outliers exceeding 3 standard deviations (SD)—revealed a significant age-related decline in both the HTH and Ofac within the AA group. Additionally, the inclusion of the nucleus accumbens and red nucleus in PC2 may have masked this underlying association.

These findings illustrate the complementary strengths and limitations of both approaches. Although ROI-based PCA reduces the multiple-comparison burden and captures shared variance across brain regions, it can obscure the contributions of individual anatomical structures and complicate the biological interpretation of component-level findings. Conversely, multivariable regression analyses of individual ROIs provided greater anatomical specificity, revealing distinct regional patterns of age-related variation in *BP_ND_*. Together, these complementary approaches offer a more comprehensive characterization of age-related changes in the LC–NE system.

Several key findings warrant further discussion.

### 4.1. Race-Stratified Patterns of Regional Brain Aging

Our findings revealed distinct race-stratified patterns of age-related changes in regional *BP_ND_*. Age-related declines were observed predominantly in the hypothalamus (HTH) and olfactory regions (LOfac/ROfac) among Black/African American (AA) participants, whereas declines in the red nucleus (RN) and thalamic subregions, including the medial dorsal nucleus (MD) and pulvinar (Pul), were more evident among White participants. These findings suggest heterogeneity in the regional distribution of age-related changes in the LC–NE system across the demographic groups examined.

We interpret these patterns within a broader framework of differential exposure to social, environmental, and health-related stressors that may influence biological aging. However, because race is a social construct encompassing heterogeneous lived experiences and structural conditions, these subgroup differences should not be interpreted as evidence of intrinsic biological differences between racial groups. Further investigations incorporating direct measures of chronic stress, socioeconomic conditions, vascular risk, and relevant neuropathological processes are underway to elucidate the mechanisms underlying these observed patterns.

### 4.2. Age-Related Decline in the Hypothalamus Among AA Participants

A significant age-related decline in HTH *BP_ND_* occurred among AA participants (−1.5%/year; **Table 4**), with a more pronounced decline observed among female participants in the sex-stratified analysis (−1.8%/year; **Table 5**). These findings identify the hypothalamus as a key region of interest for further investigation of demographic variation in age-related changes within the LC–NE system.

The hypothalamus plays a central role in regulating the hypothalamic–pituitary–adrenal (HPA) axis, which coordinates neuroendocrine responses to stress. Chronic exposure to psychosocial and environmental stressors can contribute to sustained physiological activation and cumulative allostatic load. The *weathering hypothesis* proposes that prolonged exposure to adverse social and environmental conditions can accelerate the deterioration of physiological health, contributing to disparities in health outcomes [21–23].

Our findings align with this conceptual framework, showing an age-related decline in HTH *BP_ND_* among AA participants. One possible explanation is that cumulative stress exposure contributes to altered noradrenergic function within hypothalamic projection regions. Further investigations incorporating direct measures of lifetime stress exposure or allostatic load, alongside larger subgroup-specific samples, are needed to validate these proposed mechanisms.

### 4.3. Age-Related Changes in the Olfactory Regions Among AA Participants

Age-related declines in *BP_ND_* within the olfactory regions were also evident among AA participants. In the race-stratified analyses, the estimated declines were −0.6%/year in both the left (LOfac) and right (ROfac) olfactory regions (**Table 4**). The sex-stratified analyses further identified a significant age-related decline in LOfac among female participants (−0.6%/year; **Table 5**).

Olfactory regions are closely interconnected with—and anatomically adjacent to—the orbitofrontal cortex (OFC), which serves as a key site for secondary olfactory processing as well as emotional regulation, decision-making, and the evaluation of salient stimuli. Because the OFC and associated olfactory networks are functionally coupled to neural systems that respond to stress, elevated norepinephrine (NE) signaling under acute stress can alter prefrontal and olfactory network function, shifting processing toward more immediate or habitual responses.

Previous research has also reported racial-group differences in structural brain measures within this broader ventral frontal network, including OFC-related volumes or ratios [24]. However, such findings do not directly establish a mechanism for the PET associations observed here. Differences in structural anatomy, noradrenergic terminal function, and tracer binding represent distinct biological measures and should not be assumed to vary in parallel.

Research linking the degeneration of locus coeruleus noradrenergic projections to olfactory dysfunction highlights the possibility that olfactory pathways are affected during early neurodegenerative processes [25]. This literature provides a strong rationale for investigating the olfactory regions as potential markers of Alzheimer’s disease (AD) related LC–NE system alterations.

Taken together, these findings identify the olfactory regions as promising targets for studying age-related noradrenergic changes, particularly in populations experiencing disparate social and environmental exposures. These observations underscore the need for future studies to determine whether these changes are specific to AD and to evaluate whether altered olfactory-region *BP_ND_* predicts subsequent olfactory or cognitive decline.

### 4.4. Age-Related Changes in the Red Nucleus and Thalamic Subregions Among White Participants

In contrast to the patterns observed in the hypothalamus and olfactory regions, age-related declines in *BP_ND_* within the RN and thalamic subregions were more pronounced among White participants. Significant declines were observed in the RN (−0.6%/year), MD (−1.0%/year), and Pul (−1.0%/year) (**Table 4**).

The RN contributes to motor-system coordination, whereas the MD and Pul participate in distributed thalamocortical circuits involved in executive function, attention, sensory processing, and higher-order cognition. Age-related changes in these regions may therefore reflect alterations in neural systems supporting motor and cognitive function.

#### Potential relevance to Alzheimer’s disease (AD) pathology

Previous studies have reported differences in the distribution of AD-related and vascular neuropathology across demographic populations. Some studies have emphasized the contribution of amyloid and tau pathology to cognitive impairment in White populations, whereas others have highlighted the importance of cerebrovascular disease and white matter hyperintensities (WMH) in Black populations [26–34]. These findings underscore the need to consider multiple, potentially co-occurring pathological processes when interpreting demographic differences in brain aging.

#### Regional Sensitivity

Our findings of significant age-related declines in the RN and thalamic subregions (MD and Pul) within our White cohort are consistent with existing literature. For example, the Alzheimer’s Disease Neuroimaging Initiative (ADNI) has identified thalamic abnormalities in AD-related neurodegeneration [35]. However, ADNI cohorts have historically included substantially more White than Black participants, with reported ratios of approximately 15:1 to 16:1 in the literature [2]. This demographic imbalance limits the precision and generalizability of subgroup comparisons, potentially biasing which patterns are most readily characterized in existing datasets.

Accordingly, our findings highlight the critical need for further research investigating the relationships among regional noradrenergic changes, neurodegenerative pathology, and vascular contributions to brain aging across diverse populations.

### 4.5. Differences in Age-Related Patterns Between Midlife and Later Life

An important consideration is the contrast between the present older cohort (ages 55–75 years) and our previous study of a younger cohort (ages 25–55 years), which revealed significant age-related declines across multiple ROIs among Black participants relative to age-matched White participants [13]. Although the MD was not examined in the earlier cohort, these collective findings provide an opportunity to consider whether the regional distribution of age-related changes differs across both the lifespan and demographic groups.

In the current older cohort, MD *BP_ND_* declined significantly with age among White participants but not among Black participants. Together with our earlier findings, this pattern raises the possibility that the regional expression of age-related changes in the LC–NE system varies dynamically across the lifespan and across demographic groups.

These patterns align with the “accelerated aging” framework, which suggests that brain aging becomes more pronounced in late life for Latinx and White adults, whereas Black adults exhibit an accelerated pattern of brain aging that begins in midlife. This interpretation is supported by broader research indicating that the timing and distribution of biological aging differ across populations and are influenced by cumulative social and environmental exposures [36,37]. However, because the younger and older cohorts represent distinct age ranges and may differ in other sample characteristics, the observed contrast cannot establish a true longitudinal trajectory or definitively demonstrate that one group experiences earlier aging while another experience accelerated aging later in life.

Longitudinal studies spanning midlife and older adulthood are needed to determine whether the regional patterns identified here reflect distinct differences in the onset, rate, or anatomical distribution of age-related change. Such studies should also incorporate direct measures of chronic stress, vascular health, socioeconomic exposures, and neurodegenerative pathology.

Nevertheless, within the current older cohort, the regional findings suggest that age-related changes are not uniformly distributed throughout the LC–NE system. Instead, the hypothalamic and olfactory regions showed more pronounced age associations among AA participants, whereas the RN and thalamic subregions showed more pronounced associations among White participants. These observations strongly support further investigation of region-specific aging trajectories rather than a single, uniform model of brain aging.

### 4.6. Sex Differences in Age-Related Changes in the LC–NE System and Potential Relevance to Alzheimer’s Disease Susceptibility

Women account for a disproportionate share of AD cases. While disparities in life expectancy and age distribution contribute to this variance, research increasingly recognizes the critical roles of genetic, hormonal, biological, and socioenvironmental factors [38–41].

In the present study, age-related declines in *BP_ND_* were detected predominantly among female participants across several ROIs [Tables 4-6]. Notably, the RN demonstrated a significant age × sex interaction; follow-up analyses identified significant age-related declines among female participants (*β* = −0.009, 95% CI [−0.015, −0.003]), whereas this association was not significant among male participants (Figure 7). These findings suggest that sex modifies the relationship between age and regional *BP_ND_* within the RN.

The LC–NE system contributes crucially to attention, arousal, stress regulation, and cognitive function. Because noradrenergic dysfunction is closely implicated in neurodegenerative disorders like AD, sex-specific variations in the age-associated changes within noradrenergic terminal regions warrant deeper investigation as potential drivers of late-life brain health disparities.

Future studies incorporating longitudinal PET imaging, direct measures of noradrenergic function, and serial tracking of amyloid, tau, and cognitive performance will be essential to determine whether sex-related differences in regional *BP_ND_* predict subsequent neurodegenerative risk.

### 4.7. The Dying-Back Phenomenon in Noradrenergic Neurons

Noradrenergic neurons can undergo a pattern of degeneration commonly referred to as *dying-back degeneration*, in which distal axons and synaptic terminals deteriorate before substantial loss of the parent neuronal cell bodies. This phenomenon has been described in several neurodegenerative conditions, including Parkinson’s disease and AD, as well as in disorders affecting peripheral sympathetic noradrenergic fibers [25,42–44].

Because the LC is the primary source of noradrenergic projections to widespread brain regions, changes in the terminal projection fields can provide crucial, complementary information about LC–NE system integrity. In the present PET study using [¹¹C]MRB, age-related associations were observed across several projection regions, including the HTH, olfactory regions, RN, and thalamic subregions. Notably, some of these regional associations were more pronounced than those observed within the LC itself.

While this pattern is compatible with the *dying-back* hypothesis—wherein distal noradrenergic terminals exhibit early alterations prior to overt soma loss—an important methodological alternative must also be considered. Because the human LC is a small, elongated nucleus (∼2.5 mm in diameter), PET quantification within this region is inherently limited by spatial resolution, making LC measurements more vulnerable to partial volume effects (PVEs) and lower signal-to-noise ratio than larger projection regions.

Such reduced measurement precision could attenuate the apparent statistical effect size within the LC core independently of underlying biological differences. Nevertheless, whether driven primarily by early distal terminal vulnerability, superior measurement precision in larger volumes of interest, or a combination of both, these findings demonstrate that examining [^11^C]MRB binding across terminal projection fields provides a broader and more robust readout of age-related LC–NE system alterations than imaging the small anatomical volume of the LC alone.

### 4.8. Comparison of Two LC Biomarkers Measured Using Simultaneous PET/MRI

This comparison evaluates two complementary biomarkers of the LC: norepinephrine transporter (NET) availability measured via [¹¹C]MRB-PET and neuromelanin (NM)-sensitive MRI signal quantified as contrast-to-noise ratio (CNR). The central finding is that these biomarkers exhibit distinct age-related patterns that vary significantly by race.

Specifically, the PET biomarker demonstrated an overall linear decline with age, whereas the MRI biomarker exhibited a nonlinear trajectory driven primarily by the pattern observed among White participants. In AA participants, the PET signal declined continuously with age, while the MRI signal remained comparatively stable. Crucially, CNR serves as an indirect metric and is not a direct measure of LC neuron count or functional integrity.

Overall, our most robust finding is the clear divergence between these two in vivo LC biomarkers. While NET availability exhibits a steady age-related decline—potentially more pronounced among AA participants— the NM-sensitive MRI signal displays a separate, race-dependent aging profile. These disparate trajectories provide a compelling rationale for utilizing multimodal imaging frameworks to capture the full complexity of LC aging, while leaving the precise underlying mechanisms to be definitively tested in subsequent analyses. Integrating these findings with the strategic assessment of multiple downstream projection regions further underscores the utility of [¹¹C]MRB-PET for mapping systemic noradrenergic vulnerability throughout the brain.

### 4.9. Limitations of the study

#### a. Evaluation of APOE genotype

Although evaluation of APOE genotype is part of our broader study scope (as noted in Methods, Section 2.0, Study scope), APOE-**ε4** status was not included in the current imaging analyses. Given ancestry-related differences in APOE-**ε4** allele frequency and its strong association with Alzheimer’s disease risk, the absence of APOE genotyping in the present models is a limitation.

#### b. Biological interpretation of regional NET differences

While postmortem and preclinical literature suggests that NET loss in AD is often associated with locus coeruleus degeneration, our in vivo PET measurements cannot differentiate between structural loss of noradrenergic terminals, downregulation of transporter expression, or functional changes in transporter trafficking and synaptic norepinephrine competition.

Further, direct associations with cognitive decline, *APOE* ε 4 status, and established AD fluid/imaging pathology (e.g., pTau) will be evaluated in dedicated subsequent analyses from this cohort.

#### c. Weathering hypothesis

The present manuscript focuses specifically on the primary baseline (Time 1) dynamic [^11^C]MRB PET/MRI neuroimaging findings. While our findings align with the conceptual framework of the weathering hypothesis, further investigations incorporating direct measures of lifetime stress exposure or allostatic load, alongside larger subgroup-specific samples, are needed to validate these proposed mechanisms.

## 5. Conclusions

Our findings from [¹¹C]MRB PET/MR imaging provide neurobiological evidence of heterogeneous age-related changes in regional NET availability across the LC–NE system. By combining ROI-PCA with multivariable regression analyses of individual ROIs, we identified demographic patterns that would have been difficult to characterize using either approach alone.

Three primary observations emerged. First, age-related declines in *BP_ND_* were more pronounced in the hypothalamic and olfactory regions among AA participants, whereas declines in the RN and thalamic subregions were more prominent among White participants. Second, several regional age associations were detected predominantly among female participants, highlighted by a significant age × sex interaction in the RN. Third, the spatial distribution of these associations suggests that age-related changes in the LC–NE system are not uniform across anatomical projection fields.

These findings motivate an LC–NE weathering hypothesis, postulating that cumulative exposure to chronic social and environmental stressors contributes to accelerated age-related alterations in noradrenergic function. Under this proposed framework, systemic disparities in stress exposure and associated contextual factors influence the timing, rate, and regional distribution of changes in NET availability. Consequently, the hypothalamus and olfactory regions represent particularly relevant targets for investigating these processes among AA participants, whereas the RN and thalamic subregions warrant targeted investigation regarding age-associated changes among White participants.

Future longitudinal studies integrating [¹¹C]MRB PET/MR imaging with direct metrics of allostatic load, vascular health, neurodegenerative pathology, and cognitive performance will be essential to test this framework. Such work holds the potential to clarify whether regional NET availability serves as a sensitive indicator of early LC–NE alterations and to determine how these regional shifts contribute to individual differences in brain aging and differential susceptibility to neurodegenerative disease.

## CONTRIBUTION TO THE FIELD

- Our simultaneous PET/MR imaging of the LC-NE system advances biomarker discovery and revealing distinct patterns of racial divergence, accelerated aging and sexual dimorphism.
- These findings provide robust neurobiological evidence supporting the weathering hypothesis and accelerated aging frameworks within vulnerable populations. We propose that chronic stress-- disproportionately experienced by AA individuals and females--accelerates NET depletion at terminal projection sites.
- The selective vulnerability of the HTH and OFC (primary nodes in the LC-regulated stress circuit) suggests that these structures serve as early biomarkers for systemic LC-NE failure, potentially underlying the higher clinical prevalence of Alzheimer’s disease in these demographic groups.
- Our results characterize the LC-NE system as a primary site of accelerated biological aging driven by high-stress environments. Consequently, [¹¹C]MRB PET/MR imaging offers an objective tool for monitoring neural resilience and mapping the neurological impacts of health disparities in at-risk populations.

## ETHICS STATEMENT

This study was conducted in accordance with the Declaration of Helsinki. All PET/MR scans employed the same NET ligand ([^11^C]MRB), utilizing consistent production and imaging protocols. Each study was approved by the U.S. Food and Drug Administration (FDA) under IND 159596 (original IND 071928), sponsored by Dr. Ding, and our Institutional Review Board (IRB) at New York University School of Medicine (NYU Grossman School of Medicine Federal wide Assurance (FWA00004952)). Informed consent was obtained from all participants following a comprehensive explanation of the study.

## AUTHOR CONTRIBUTIONS

**Y.-S.D.:** Conceptualization, project initiation, study design, supervision, data collection, data analysis, and funding acquisition. **E.P.:** Formal statistical analysis, methodology, and software implementation. **Y.-S.D.:** Manuscript drafting. **Y.-S.D. and E.P.:** Interpretation of study outcomes and manuscript editing. **A.B., A.K., T.G., U.C., and J.C.:** Data analysis. **J.C.:** PCA morphometry mapping. **A.M. and H.R.:** Data analysis software resources. **S.J., A.C., M.A., O.C., N.A., J.B., and S.G.:** Participant recruitment and data collection. **S.J.:** Supervised statistical analysis. **R.O. and S.S.:** Clinical interviews and interpretation of blood biomarkers. All authors have read and approved the final version of the manuscript.

## Data Availability

The data supporting the findings presented in this study are available within the article. Because the primary study is ongoing, individual-level raw data will not be shared publicly at this time.

## ACKNOWLEDGEMENT

The authors acknowledge the REACT Study participants and the support from NYU School of Medicine Department of Radiology. PI Y.-S.D. had full access to all the data in the study and takes responsibility for the integrity of the data and the accuracy of the data analysis.

The authors also acknowledge Dr. Mara Mather team for their initial assistance on the TSE imaging.

## Abbreviations

The following abbreviations are used in this manuscript:

Amy: amygdala
Acc: nucleus accumbens
Hip: hippocampus
Ofac: olfactory region
Pal: pallidum (Globus Pallidus)
ThlP: thalamus
Cdt: caudate
Put: putamen
Ins: insular
BS: brain stem
Occi: occipital cortex
HTH: hypothalamus
RN: red nucleus
MD: medial dorsal nucleus
VlP: ventrolateral posterior nucleus
VPl: ventral posterolateral nucleus
Pul: pulvinar nucleus
LC: locus coeruleus
DRN: dorsal raphe nucleus
PET: positron emission tomography
MR: magnetic resonance
[^11^C]MRB: carbon-11 radiolabeled methyl reboxetine
NE: norepinephrine
NET: norepinephrine transporter
AA: African American
nhW: non-Hispanic White
ROI: region of interest
BP_ND_: binding potential
NM: neuromelanin
PCA: Principal Component Analysis
FDR: false discovery rate
HPA: hypothalamic-pituitary-adrenal (axis)

